# Fee-for-service or flat fee: which provider payment mechanism would be more strategic for reimbursing care for children under five in Senegal, amid partner disengagement and tighter fiscal space?

**DOI:** 10.64898/2026.12.19.26370965

**Authors:** Seyni Mbaye, Ibrahima Seck

## Abstract

Senegal’s Agency for Universal Health Coverage pays public health posts a flat fee of 1,400 francs for each illness episode in children under five but plans to replace this arrangement with fee-for-service in 2027. The agency’s decision rests on three assumptions: health posts claim the fee at every visit, the fee exceeds the cost of most episodes, and posts withhold medicines covered by the scheme. Focusing on malaria, diarrhea, and acute respiratory infections, we examined these assumptions through an ex-ante policy evaluation using routine data from 442 health posts across four regions between 2022 and 2025. We estimated the ratio of recorded consultations to new cases using fixed-effects models, costed protocol-based care at regulated public prices, assessed cases left untreated despite medicine availability, and compared expenditure under alternative payment mechanisms for equivalent care. The estimated ratio was 0.93 recorded consultations per new case (95% confidence interval 0.88–0.99), but was 0.98 (0.94–1.01) among posts reporting in at least 75% of months. The median cost of protocol-based care was 836 francs per episode, below the flat fee in 99.7% of health posts. The flat-fee arrangement generated payments of 630.2 million francs between 2022 and 2025, compared with 410.3 million under fee-for-service and 409.8 million under an illness-specific fee. Among cases in which the medicine was reported in stock, 5.9% had no corresponding treatment recorded; this measure was sensitive to differences in the timing of case and treatment reporting. The results did not support the assumption that posts systematically claim reimbursement at every recorded visit. They confirmed that the flat fee exceeded the cost of protocol-based care in almost all posts, while evidence of systematic medicine withholding was not robust to the sensitivity analysis. Revising the flat fee according to illness, alongside claims verification and timely reimbursement, may therefore offer a more efficient purchasing arrangement.

## Introduction

Strategic purchasing, the evidence-based allocation of pooled funds to providers, is central to universal health coverage [1–4]. Provider payment is the purchaser’s most direct lever, and each method sends distinct signals on volume, cost and quality [5–8]. Fee-for-service rewards volume, whereas a fixed payment per episode rewards efficiency but invites providers to split episodes or withhold inputs [9].

These choices matter most when care is free at the point of use. Removing user fees increases service use, especially among poorer households, and is associated with better health [10–12], but only if facilities are reimbursed adequately and on time [13]. With global health actors no longer supporting user fees [14], the question is how to pay providers for free care. In Africa, late payment by purchasers has led providers to levy informal charges [15], and facilities to ration care and charge for services meant to be free [16–18].

Senegal has exempted children under five from fees in public facilities since October 2013 [19,20]. Each month, health posts claim a flat fee of 1,400 francs per illness episode, covering the consultation, tests, and generic medicines [19]. In 2024, the scheme cost its purchaser, the Senegalese Agency for Universal Health Coverage (SEN-CSU), 2.64 billion francs, 16% of its free-care spending. SEN-CSU’s medical control missions also found that families were often charged for entitled services and most posts were not dispensing covered medicines. The agency attributes these failures to the flat fee and proposes paying health posts for each consultation, test and medicine from 2027. Its case rests on the following three hypotheses: posts claim the fee at every visit rather than once per episode (H1), the fee exceeds the cost of most episodes (H2), and providers withhold covered medicines (H3).

The reform comes as health resources tighten both internally and externally. Development assistance for health fell by 21% between 2024 and 2025, to its lowest level since 2009, and by 25% in sub-Saharan Africa [21]. In Senegal, after reports of underreported debt, the International Monetary Fund (IMF) estimated public sector debt at 132% of gross domestic product at the end of 2024 [22], and projected debt service for 2026 rose to 5,490 billion francs from 3,240 billion [23]. Under such constraints, a change that is costly to reverse should not rest on untested assumptions, particularly as fee-for-service carries well-documented risks such as increasing visits and services [24], physicians adjusting volume when fees change [25], distorted prices driving overuse of drugs and tests [26], and purchasers often lacking the capacity to verify claims [27]. Yet evidence on changing payment methods in low-income countries remains scarce, and we found no study that tested a purchaser’s own hypotheses with routine data before such a change.

This study tested SEN-CSU’s three hypotheses with routine data before the reform. Its objectives were to estimate how many visits posts record per episode (H1), to compare the flat fee with the cost of protocol care and with the value of the care posts record (H2), to measure whether covered medicines are dispensed when they are in stock (H3), and to compare what each payment mechanism would pay for the same care, from 2022 to 2025 and projected to 2030. The aim was to determine whether the problems SEN-CSU observes lie in the payment mechanism, in its price, or in how it is applied and paid.

## Methods

### Study design and setting

This ex-ante policy evaluation was a retrospective observational study of routine facility data, testing the hypotheses behind a planned change in provider payment before it takes effect. The unit of observation was the post-month (one health post in one calendar month), from January 2022 to December 2025.

Health posts are the first level of public care in Senegal. Usually run by a head nurse (*infirmier chef de* poste), they treat common childhood illnesses using the Integrated Management of Childhood Illness (IMCI) protocol [28]. For a child under five, the post charges the family nothing and, each month, claims the flat fee for each episode from SEN-CSU through the district health team (Fig. 1). Although the policy covers all illnesses, we focused on malaria, diarrhea, and acute respiratory infections, the most common among children.

**Fig 1.**
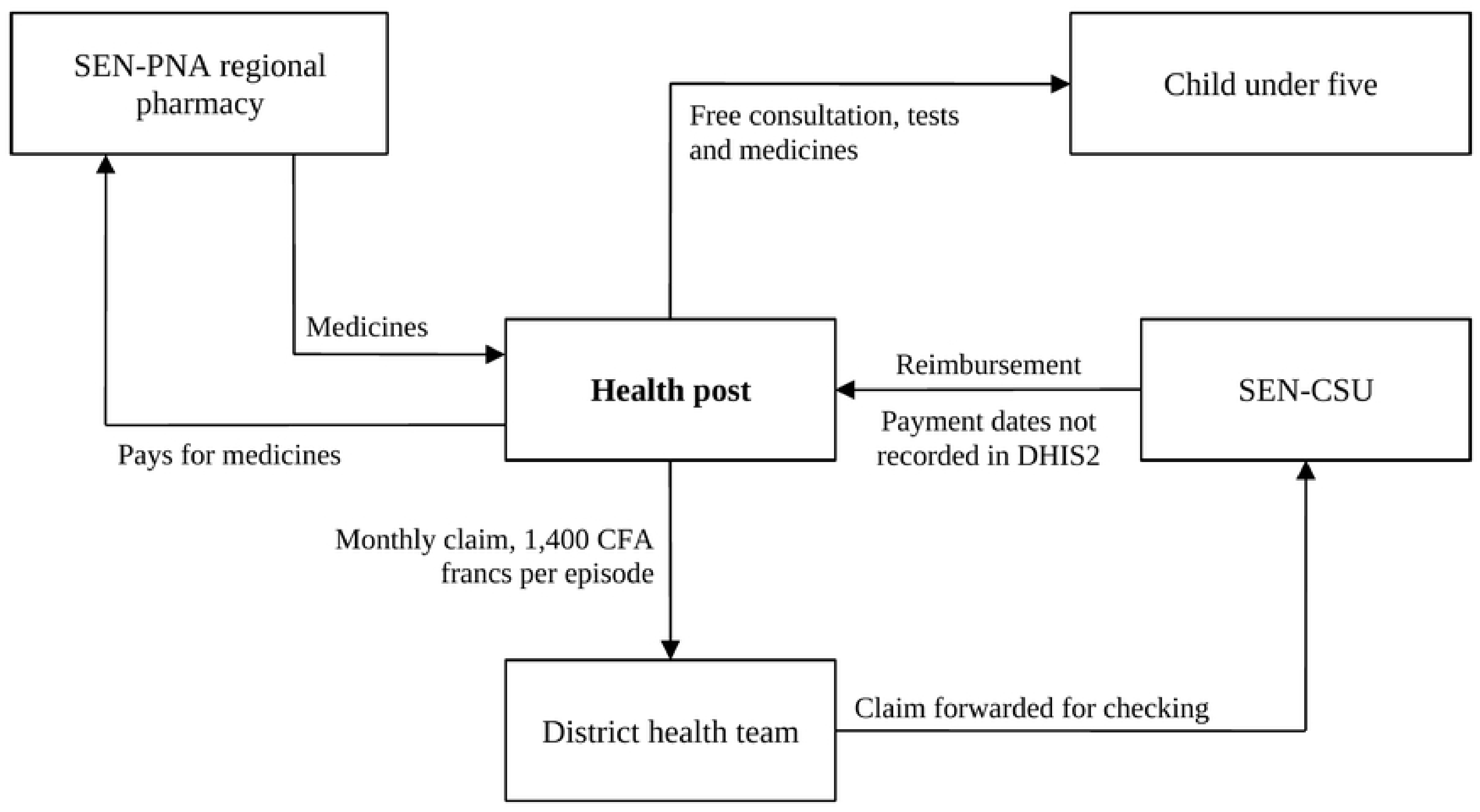
Payment and medicine circuit for free care of children under five at health posts.

Malaria rapid diagnostic tests and artemisinin-based combination therapy are free under the national malaria program [29,30]. The post buys other medicines, such as amoxicillin, oral rehydration solution (ORS) with zinc, and paracetamol, from the national supply agency (SEN-PNA) through its regional pharmacies, at regulated margins of 15% at the district depot and 35% at the health post [31]. The flat fee must cover their cost for covered children. Cost-recovery revenue mainly sustains the revolving drug fund and does not cover all running costs [32].

The study covered all public health posts in the 19 districts of four regions chosen for geographic spread: Kaolack (center), Saint-Louis (north), and Kédougou and Tambacounda (south-east). The latter two are among the country’s poorest, where free care matters most; in 2021 to 2022, 65.7% of the population of Kédougou and 62.8% of Tambacounda lived below the poverty line [33].

### Hypotheses and decision rules

H1 is supported if recorded visits per new episode are significantly above one. H2 is supported if the cost of protocol care at a post, averaged over its case mix, is significantly below 1,400 francs and flat-fee payments exceed the value of recorded care. H3 is supported if most posts that saw pneumonia or diarrhea cases while the protocol medicine was in stock had potential non-dispensing in at least one month.

### Data, analysis samples and definitions

We extracted monthly data from four DHIS2 reports: curative activity (new cases seen and treated, and consultations), child health (pneumonia cases and amoxicillin treatments, diarrhea cases and ORS and zinc treatments, and cough or cold cases), malaria (positive rapid diagnostic tests in children aged 0 to 4 years) and stock (days out of stock of amoxicillin and of ORS and zinc). Counts were summed across age groups (0 to 11 and 12 to 59 months) and sex. Totals agreed with an extract made the previous day in 99.8% of post-months.

Of the 458 public health posts listed in DHIS2 in the four regions, 442 (21,216 post-months) formed the study population. Fig. 2 shows the exclusions and the posts and post-months used in each analysis, including the illness sample (post-months with new cases, consultations, child health and malaria reports, and no more cases of the four illnesses than new cases).

**Fig 2.**
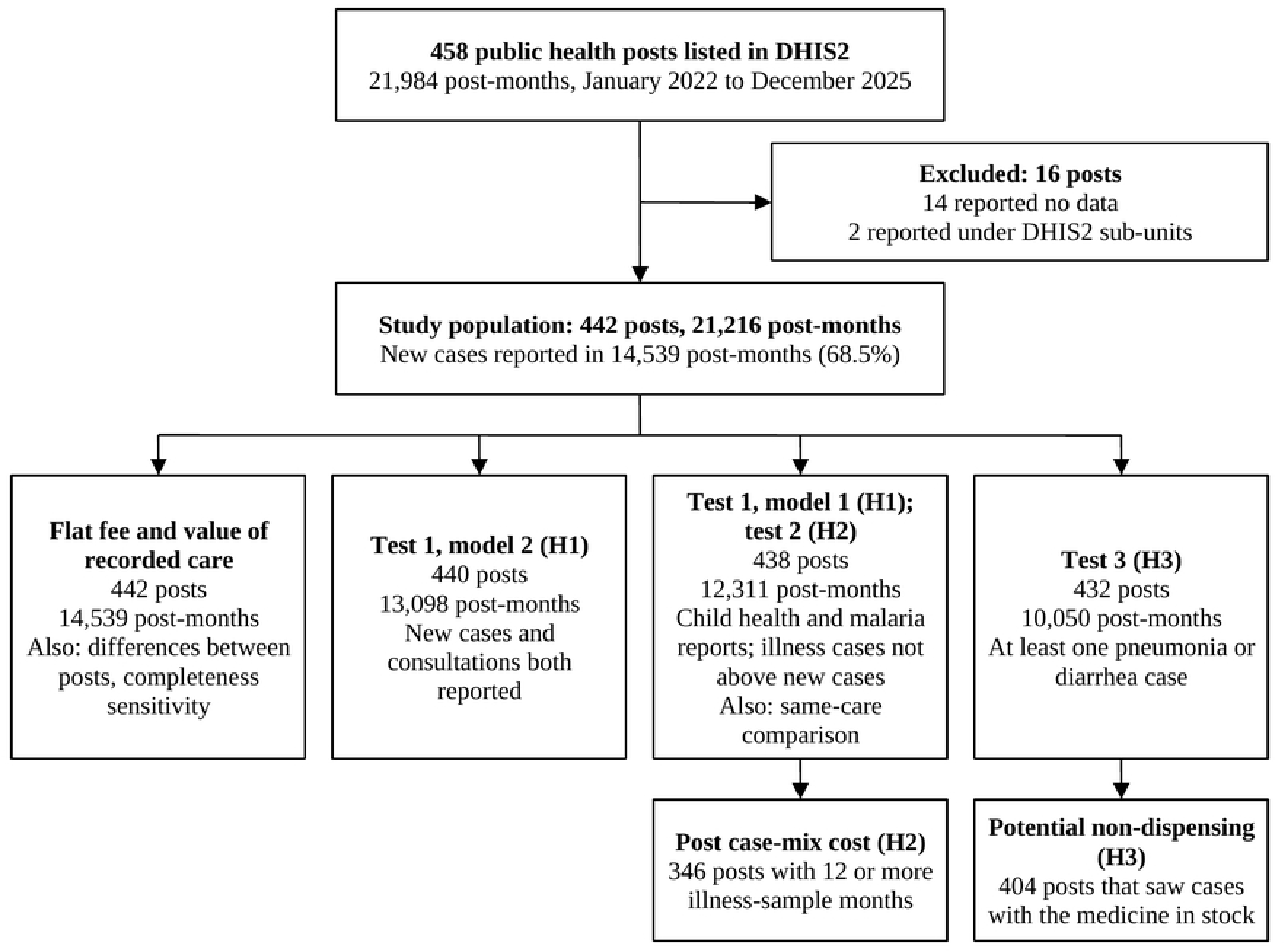
Health posts and post-months in each analysis.

Table 2 defines the measures used in the three tests.

**Table 2.** Definitions of the main measures.

| **Measure** | **Definition** |
|---|---|
| Episode (new case) | A new case seen and treated at the post, from the curative activity report; one new case marks one illness episode |
| Recorded visit (consultation) | A consultation recorded at the post, from the curative activity report; includes first and follow-up visits |
| Episodes of the four illnesses | New cases of malaria (positive rapid diagnostic test), diarrhea, pneumonia, and cough or cold, from the malaria and child health reports |
| Standard episode and protocol cost | The care the IMCI protocol prescribes for one episode of an illness, valued at what a family would pay without free care, namely the consultation fee plus protocol medicines at public prices (Table 3) |
| Public price | SEN-PNA cession price × 1.15 (district depot margin) × 1.35 (health post margin), that is, × 1.5525 at the counter |
| Post case-mix cost | A post's mean protocol cost per episode, weighting each illness by the post's episodes in the illness sample |
| Flat-fee payment | 1,400 CFA francs per new case, claimed once per episode |
| Value of recorded care | The consultation fee (500 francs) per new case plus the medicines DHIS2 records, at public prices (518 francs per amoxicillin course, 349 francs per ORS and zinc kit and 543 francs of paracetamol per positive malaria test), that is, what fee-for-service at public prices would pay for the recorded care. |
| Untreated case | Pneumonia cases minus amoxicillin treatments recorded, and diarrhea cases minus ORS and zinc treatments recorded, in the same post-month; zero when treatments equal or exceed cases |
| Medicine in stock | A post-month in which the stock report was submitted and showed no day out of stock of the medicine (amoxicillin, or the ORS and zinc co-pack) |
| Potential non-dispensing | An untreated case in a post-month with the medicine in stock |
| Gap | Flat-fee payments minus the value of recorded care, as a percentage of flat-fee payments |

### Test 1: visits per episode (H1)

We estimated, by ordinary least squares with post and calendar-month fixed effects (model 1):

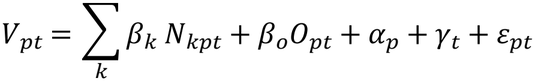

where *V*_pt_ is the number of consultations at post *p* in month *t*, *N*_kpt_ the new cases of illness *k* (malaria confirmed by rapid test, diarrhea, pneumonia, and cough or cold), *O*_pt_ the new cases of all other conditions, *α*_p_ and *γ*_t_ the post and month fixed effects, which absorb stable differences between posts and seasonal or national shocks, and *ε*_pt_ the error term. The coefficient *β*_k_ is the mean number of recorded visits per episode of illness *k*, and *β*_o_ the same for other conditions. Model 2 replaced these terms with all new cases, so that *β* is the mean number of recorded visits per episode of any illness:

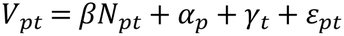

Model 2 tests H1 directly, because the flat fee is paid per episode whatever the illness; model 1 shows which illnesses generate repeat visits. Standard errors were clustered by post. We tested *β* and *β*_k_ against 1 with two-sided z tests and, because H1 implies more than one visit per episode, with one-sided (> 1) tests. To size the risk, we weighted the model 1 coefficients by the 2024 case mix, set coefficients below one to one because every episode has at least one visit, and counted each recorded visit beyond the first as the extra claim that per-visit claiming would generate.

### Test 2: cost of a standard episode (H2)

A standard episode [28] was valued as defined in Table 2, using the 500-franc consultation fee and SEN-PNA cession prices [34] (Table 3). Doses followed protocol age bands [28,35]. Malaria tests and artemisinin-based combination therapy, being free [29], were not costed.

**Table 3.** Cost of a standard episode by illness (in francs)

| **Illness** | **Protocol medicines (SEN-PNA cession price)** | **Medicines at cession price** | **Medicines at public price (× 1.5525)** | **Cost per episode, cession prices (consultation fee is 500 francs)** | **Cost per episode, public prices (consultation fee is 500 francs)** |
|---|---|---|---|---|---|
| Malaria | Paracetamol syrup 120 mg/5 ml, one 100 ml bottle (350); rapid test and artemisinin-based combination therapy free | 350 | 543 | 850 | 1,043 |
| Diarrhea | ORS and zinc, one kit (225) | 225 | 349 | 725 | 849 |
| Pneumonia | Amoxicillin 250 mg dispersible, 16.2 tablets (20.58 per tablet), and one bottle of paracetamol syrup (350) | 684 | 1,061 | 1,184 | 1,561 |
| Cough or cold | Paracetamol syrup, half a bottle (175) | 175 | 272 | 675 | 772 |

Each post’s case-mix cost was compared with 1,400 francs with a one-sided Wilcoxon signed-rank test, and flat-fee payments for the four illnesses were compared with their protocol cost by illness, year and region.

### Test 3: dispensing of covered medicines (H3)

In each post-month with new cases reported, untreated cases were split by stock status (medicine in stock, stock-out reported or no stock report). We applied the decision rule to the 404 posts that saw cases while the medicine was in stock and counted the posts with potential non-dispensing in three or more months. Because a post may record a treatment in a different month from the case, a sensitivity analysis offset each post’s potential non-dispensing with the treatments it recorded beyond its cases in other months. We also grouped these posts by the share of their pneumonia and diarrhea cases left untreated with the medicine in stock (none, 5% or less, or more than 5%).

### Sensitivity and statistical analyses

To test the effect of incomplete reporting, we repeated the tests of H1 to H3 and the comparison of the fee with the value of recorded care among posts that reported new cases in at least 75% and at least 90% of the 48 months, and estimated 2022 to 2025 totals under full reporting by replacing each post’s unreported months with the mean of its reported months.

Analyses used Python 3.13, pandas 3.0, NumPy 2.5, SciPy 1.18, linearmodels 7.1 (two-way within estimator for the fixed-effects models) and Matplotlib 3.11. Tests were two-sided at the 5% level, except the one-sided tests of H1 and H2, specified before the analysis. For each regression, we report the coefficient with its cluster-robust standard error, 95% confidence interval, z statistic and P value, the numbers of post-months, posts (clusters) and months, three R² measures and a cluster-robust F test.

### Ethics statement

This study used secondary, aggregated and anonymous facility-level counts from DHIS2, extracted with read-only access. It included no individual-level data and no human participants, so individual consent did not apply.

## Results

### Study population

The 442 posts recorded 1,248,959 new cases and 1,124,827 consultations in the post-months they reported. Posts reported new cases in a median 79.2% of months (interquartile range 42.2% to 95.8%), and reporting fell from 70.0% of post-months in 2022 to 60.4% in 2023 before rising to 77.8% in 2025. New cases per reported post-month rose from 79 in 2022 to 90 in 2025. In the illness sample, the four illnesses accounted for 450,157 of 1,099,628 new cases (40.9%), with cough or cold accounting for 56.4% of these episodes, diarrhea for 28.3%, malaria for 7.9% and pneumonia for 7.5%. Table 4 summarizes the result of each test.

**Table 4.**
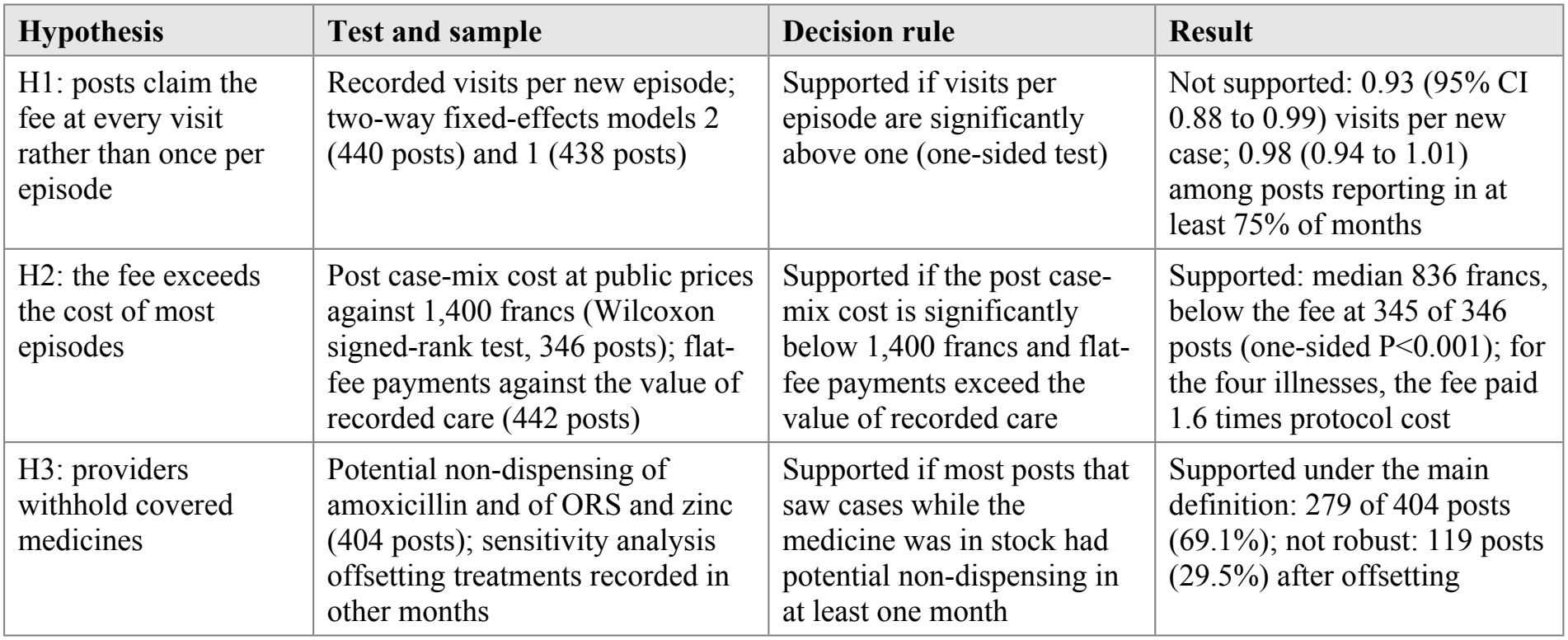
SEN-CSU’s hypotheses, tests, decision rules and results.

| **Hypothesis** | **Test and sample** | **Decision rule** | **Result** |
|---|---|---|---|
| H1: posts claim the fee at every visit rather than once per episode | Recorded visits per new episode; two-way fixed-effects models 2 (440 posts) and 1 (438 posts) | Supported if visits per episode are significantly above one (one-sided test) | Not supported: 0.93 (95% CI 0.88 to 0.99) visits per new case; 0.98 (0.94 to 1.01) among posts reporting in at least 75% of months |
| H2: the fee exceeds the cost of most episodes | Post case-mix cost at public prices against 1,400 francs (Wilcoxon signed-rank test, 346 posts); flat-fee payments against the value of recorded care (442 posts) | Supported if the post case-mix cost is significantly below 1,400 francs and flat-fee payments exceed the value of recorded care | Supported: median 836 francs, below the fee at 345 of 346 posts (one-sided P<0.001); for the four illnesses, the fee paid 1.6 times protocol cost |
| H3: providers withhold covered medicines | Potential non-dispensing of amoxicillin and of ORS and zinc (404 posts); sensitivity analysis offsetting treatments recorded in other months | Supported if most posts that saw cases while the medicine was in stock had potential non-dispensing in at least one month | Supported under the main definition: 279 of 404 posts (69.1%); not robust: 119 posts (29.5%) after offsetting |

### Hypothesis 1: about one recorded visit per episode

In model 2, the estimated ratio was 0.93 recorded consultations per new case (standard error 0.028; 95% confidence interval [CI] 0.88 to 0.99), below one (z=-2.39, P=0.017; Table 5). This is a ratio of monthly aggregate counts, not a count of visits linked to individual children: the data do not identify whether a consultation and a new case belong to the same child or episode. In model 1, the estimated ratios were 1.04 (95% CI 0.96 to 1.12) for malaria, 1.02 (0.94 to 1.10) for diarrhea, 1.03 (0.93 to 1.13) for pneumonia, 0.85 (0.67 to 1.03) for cough or cold, and 0.97 (0.93 to 1.01) for all other conditions (Fig. 3). None of the illness coefficients differed significantly from one, and none was significantly above it. Weighted by the 2024 case mix of the four illnesses, the model 1 coefficients also gave 0.93 recorded consultations per new case. When the calculation was constrained to at least one consultation per episode, the implied increase in claims from paying per recorded visit rather than per episode was 1.1% in 2024 (6.3% at the upper confidence limits). The models explained most of the variation in recorded consultations net of post and month effects (R² 0.78 for model 2 and 0.81 for model 1).

**Fig 3.**
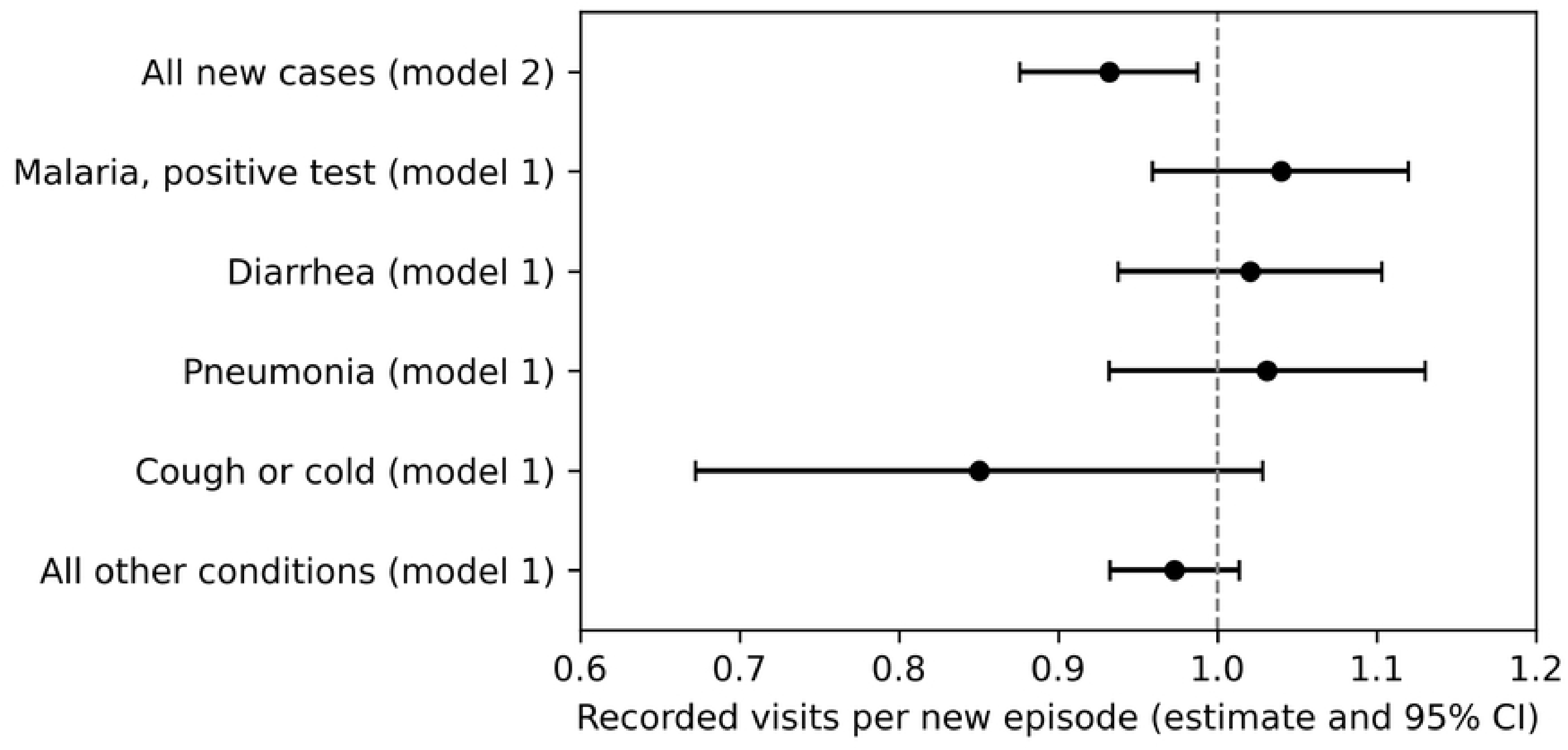
Recorded visits per new episode, all new cases (model 2) and by illness (model 1)

**Table 5.** Fixed-effects regressions of recorded visits on new episodes, and extra claims if the fee were claimed at every recorded visit (test 1)

| **A. Model 2: recorded visits per new episode of any illness** |  |  |  |  |  |  |  |  |
| **Sample** | **Post-months** | **Posts** | **Coefficient** | **SE** | **95% CI** | **z (β = 1)** | **P, β = 1** | **P, β > 1** |
|---|---|---|---|---|---|---|---|---|
| All posts | 13,098 | 440 | 0.932 | 0.028 | 0.876 to 0.988 | -2.39 | 0.017 | 0.992 |
| Posts reporting in at least 75% of months | 10,046 | 247 | 0.976 | 0.019 | 0.939 to 1.013 | -1.28 | 0.200 | 0.900 |
| Posts reporting in at least 90% of months | 7,464 | 173 | 0.987 | 0.016 | 0.955 to 1.019 | -0.78 | 0.436 | 0.782 |
| **B. Model 1: recorded visits per new episode, by illness** |  |  |  |  |  |  |  |  |
| **Sample and term** | **Coefficient** | **SE** | **95% CI** | **z (β = 1)** | **P, β = 1** | **P, β > 1** |  |  |
| **All posts (12,311 post-months, 438 posts)** |  |  |  |  |  |  |  |  |
| Malaria (positive rapid test) | 1.040 | 0.041 | 0.959 to 1.120 | 0.97 | 0.333 | 0.166 |  |  |
| Diarrhea | 1.020 | 0.042 | 0.938 to 1.103 | 0.48 | 0.628 | 0.314 |  |  |
| Pneumonia | 1.031 | 0.051 | 0.932 to 1.130 | 0.62 | 0.538 | 0.269 |  |  |
| Cough or cold | 0.850 | 0.091 | 0.673 to 1.028 | -1.65 | 0.099 | 0.950 |  |  |
| All other conditions | 0.973 | 0.021 | 0.933 to 1.014 | -1.30 | 0.193 | 0.904 |  |  |
| **Posts reporting in at least 75% of months (9,536 post-months, 246 posts)** |  |  |  |  |  |  |  |  |
| Malaria (positive rapid test) | 1.009 | 0.013 | 0.984 to 1.034 | 0.72 | 0.473 | 0.237 |  |  |
| Diarrhea | 0.985 | 0.039 | 0.909 to 1.061 | -0.38 | 0.704 | 0.648 |  |  |
| Pneumonia | 1.084 | 0.039 | 1.008 to 1.160 | 2.15 | 0.031 | 0.016 |  |  |
| Cough or cold | 0.991 | 0.025 | 0.942 to 1.040 | -0.35 | 0.725 | 0.638 |  |  |
| All other conditions | 0.983 | 0.019 | 0.945 to 1.021 | -0.88 | 0.379 | 0.811 |  |  |
| **Posts reporting in at least 90% of months (7,177 post-months, 173 posts)** |  |  |  |  |  |  |  |  |
| Malaria (positive rapid test) | 1.005 | 0.013 | 0.981 to 1.030 | 0.42 | 0.675 | 0.338 |  |  |
| Diarrhea | 0.989 | 0.038 | 0.914 to 1.064 | -0.29 | 0.775 | 0.612 |  |  |
| Pneumonia | 1.046 | 0.028 | 0.990 to 1.101 | 1.62 | 0.105 | 0.053 |  |  |
| Cough or cold | 0.998 | 0.022 | 0.956 to 1.041 | -0.08 | 0.932 | 0.534 |  |  |
| All other conditions | 0.981 | 0.023 | 0.936 to 1.026 | -0.81 | 0.417 | 0.792 |  |  |
| **C. Goodness of fit** |  |  |  |  |  |  |  |  |
| **Model and sample** | **R<sup>2</sup>, net of post and month effects** | **Within R<sup>2</sup>** | **Overall R<sup>2</sup>** | **Robust F (df)** | **P, F test** |  |  |  |
| Model 2, all posts | 0.781 | 0.819 | 0.951 | 1,071.2 (1; 12,610) | <0.001 |  |  |  |
| Model 2, posts reporting in at least 75% of months | 0.858 | 0.885 | 0.966 | 2,647.8 (1; 9,751) | <0.001 |  |  |  |
| Model 2, posts reporting in at least 90% of months | 0.873 | 0.897 | 0.972 | 3,612.8 (1; 7,243) | <0.001 |  |  |  |
| Model 1, all posts | 0.807 | 0.842 | 0.956 | 859.8 (5; 11,821) | <0.001 |  |  |  |
| Model 1, posts reporting in at least 75% of months | 0.873 | 0.898 | 0.969 | 2,283.7 (5; 9,238) | <0.001 |  |  |  |
| Model 1, posts reporting in at least 90% of months | 0.871 | 0.896 | 0.973 | 1,930.0 (5; 6,952) | <0.001 |  |  |  |
| **D. Visits per episode across the four illnesses and claims per visit, 2024** |  |  |  |  |  |  |  |  |
| **Measure** | **Value** |  |  |  |  |  |  |  |
| 2024 case mix of the four illnesses: malaria / diarrhea / pneumonia / cough or cold, % | 8.7 / 27.4 / 6.5 / 57.4 |  |  |  |  |  |  |  |
| Model 1 coefficients weighted by the 2024 case mix | 0.93 |  |  |  |  |  |  |  |
| Same, with coefficients below one set to one | 1.01 |  |  |  |  |  |  |  |
| Extra claims if the fee were claimed at every recorded visit | 1.1% |  |  |  |  |  |  |  |
| Upper bound, using the upper 95% confidence limits | 1.06 (6.3%) |  |  |  |  |  |  |  |

### Hypothesis 2: a fee above the cost of protocol care

At public prices, a standard episode cost 1,043 francs for malaria, 849 for diarrhea, 1,561 for pneumonia and 772 for cough or cold, that is, 74.5%, 60.7%, 111.5% and 55.1% of the flat fee (Table 3). Only pneumonia cost more than the fee, by 11.5%. The post case-mix cost had a median of 836 francs and was below 1,400 francs at 345 of 346 posts (Wilcoxon signed-rank W+=1, n=346, one-sided P<0.001), 40% below the fee at the median post. Regional medians ranged from 825 francs in Kaolack to 892 in Kédougou, and 42 posts drew more than 20% of their episodes from pneumonia, 18 of them in Saint-Louis.

From 2022 to 2025, the fee would have paid 630.2 million francs for the 450,157 episodes of the four illnesses, 1.6 times their protocol cost of 393.5 million, a difference of 236.7 million, or 526 francs per episode (Table 6). Cough or cold, the most frequent and cheapest episode, accounted for 159.4 million (67.3%) of the difference, and pneumonia was the only illness for which the fee fell short of protocol cost, by 5.4 million francs. Protocol cost stayed between 60% and 64% of the fee in every year and region.

**Table 6.**
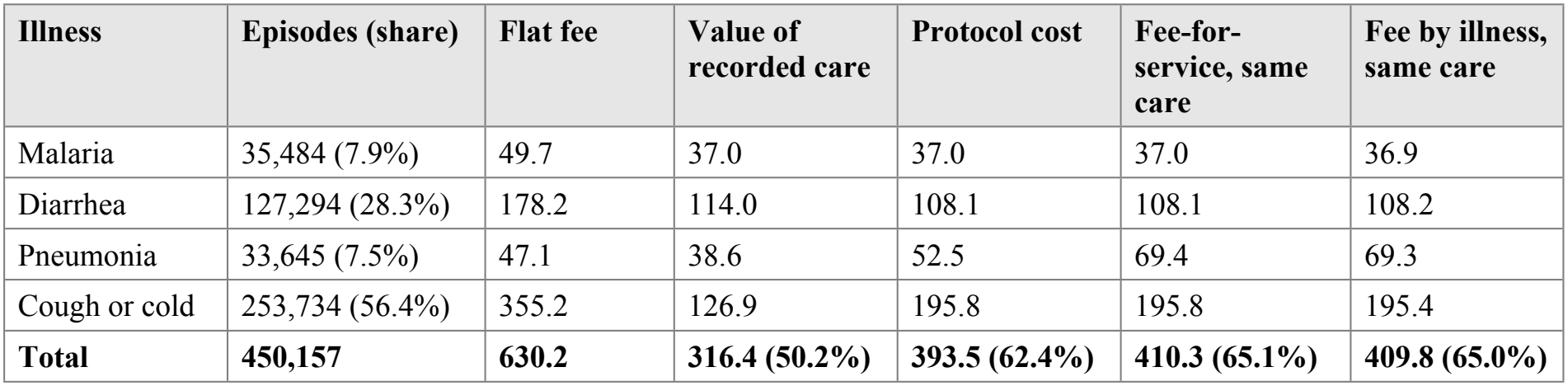
Costs per mechanism, 2022 to 2025 (in millions of francs)

| **Illness** | **Episodes (share)** | **Flat fee** | **Value of recorded care** | **Protocol cost** | **Fee-for-service, same care** | **Fee by illness, same care** |
|---|---|---|---|---|---|---|
| Malaria | 35,484 (7.9%) | 49.7 | 37.0 | 37.0 | 37.0 | 36.9 |
| Diarrhea | 127,294 (28.3%) | 178.2 | 114.0 | 108.1 | 108.1 | 108.2 |
| Pneumonia | 33,645 (7.5%) | 47.1 | 38.6 | 52.5 | 69.4 | 69.3 |
| Cough or cold | 253,734 (56.4%) | 355.2 | 126.9 | 195.8 | 195.8 | 195.4 |
| **Total** | **450,157** | **630.2** | **316.4 (50.2%)** | **393.5 (62.4%)** | **410.3 (65.1%)** | **409.8 (65.0%)** |

### Payment mechanisms compared on the same care

For the same protocol care of these episodes, including the follow-up visit for pneumonia, fee-for-service would have paid 410.3 million francs and a per-episode fee set for each illness 409.8 million, 65.1% and 65.0% of the flat fee (Table 6). The two mechanisms cost the same for the same care; they differ when visits rise, since fee-for-service pays for each extra visit and the fee by illness does not. Fee-for-service would have cost as much as the flat fee only if the volume of visits and acts had been 53.6% higher. The value of recorded care for the same episodes was 316.4 million francs, 19.6% below their protocol cost, mainly because DHIS2 does not record the paracetamol prescribed for pneumonia and for cough or cold.

### Hypothesis 3: covered medicines not dispensed while in stock

According to DHIS2 records, 7.2% of pneumonia cases (2,717 of 37,546) went without amoxicillin and 6.2% of diarrhea cases (9,114 of 148,085) without ORS and zinc; in all, 6.4% of cases (11,831 of 185,631), at 333 of the 432 posts with such cases. Of the untreated cases, 64.0% (pneumonia) and 70.1% (diarrhea) occurred in months with the medicine reported in stock (Fig 4). Of the 138,622 cases seen in such months, 8,131 (5.9%) went untreated and were classified as potential non-dispensing, 4.4% of all cases. The 910 cases left untreated during stock-outs and the 2,790 in months without a stock report were not.

**Fig 4.**
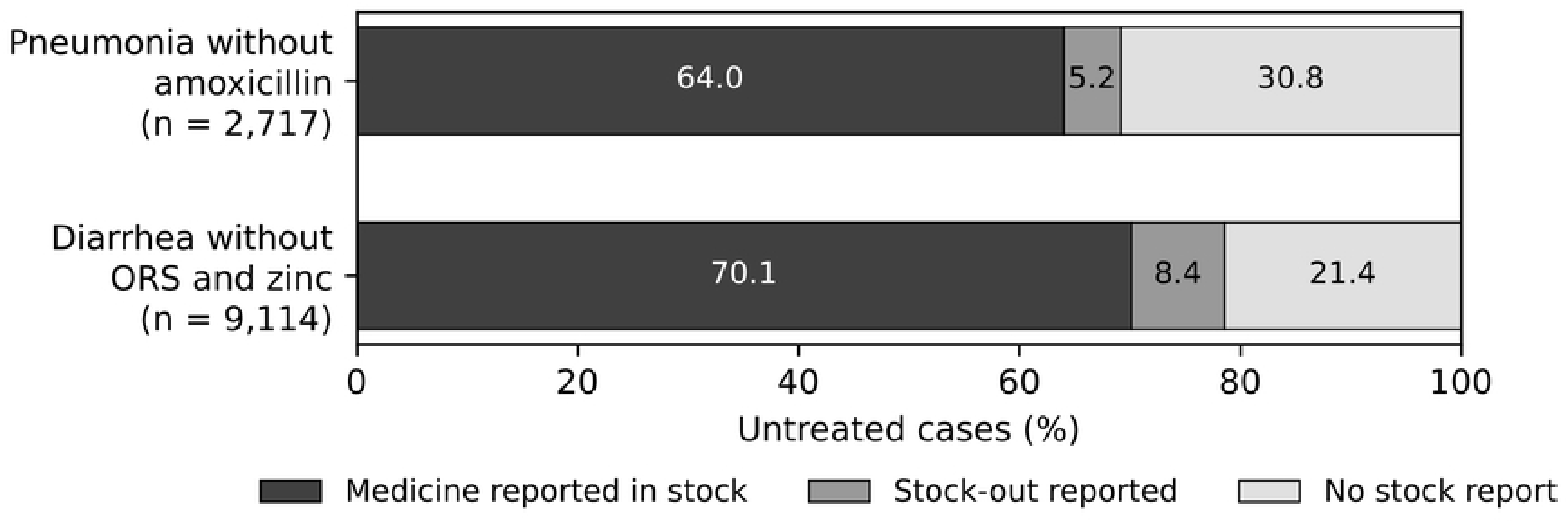
Pneumonia and diarrhea cases left untreated, 2022 to 2025 (percentage of untreated cases)

Potential non-dispensing occurred in at least one month at 279 of the 404 posts that saw cases while the medicine was reported in stock (69.1%), meeting the main decision rule for H3. It recurred in three months or more in 150 posts (37.1%), which accounted for 6,898 of the 8,131 cases (84.8%). The rule depends on how long a post is observed: it was met by 41.8% of the 158 posts that saw cases with the medicine in stock in 12 months or fewer, against 84.2% of the 101 posts with 13 to 24 such months and 88.3% of the 145 with more. In the sensitivity analysis, offsetting each post’s potential non-dispensing with treatments it recorded beyond its cases in other months left 2,196 cases at 119 posts (29.5%), fewer than the majority required by the decision rule. H3 is therefore not robust to this adjustment. These records indicate a mismatch between cases and treatments in months when stock was reported; they cannot establish that a provider deliberately refused or withheld medicine. Of the 404 posts, 125 (30.9%) left none of their cases untreated with the medicine in stock, 154 (38.1%) left 5% or fewer, and 125 (30.9%) more than 5%; the last group was most common in Saint-Louis, at 51 of 119 posts (42.9%).

### Flat fee and value of recorded care

Claimed once per new case, the fee would have paid the 442 posts 1,748.5 million francs over 2022 to 2025, 2.4 times the value of their recorded care (732.5 million), and between 2.2 and 2.4 times in every year and region. This ratio overstates the gap between the fee and the cost of care, because the value of recorded care omits most medicines given for other conditions, which made up 58.8% of new cases in reported post-months. With the four illnesses valued at protocol cost, flat-fee payments would just cover the cost of care only if each episode of another condition cost 1,750 francs, that is, 1,250 francs of care beyond the consultation, more than a pneumonia episode (1,561 francs). If posts had also claimed the fee for every consultation recorded in the same post-months, payments would have reached 3,323.3 million francs; claiming consultations in 20% of post-months would have added 315.0 million francs, and in half of them 787.4 million.

### Differences between posts

Every post received more from the flat fee than the value of its recorded care. Gaps ranged from 16.4% to 64.2% of the fee (median 59.3%, interquartile range 56.4% to 60.7%). Gaps varied far more between posts than chance allowed (overdispersion factor 97.0; between-post standard deviation 2.3 percentage points). After adjustment, 66 posts lay outside the 95% limits, 54 of them below, and 35 lay outside the 99.8% limits, all below them (Fig 5), 15 in Kédougou, including 10 of the 22 posts in Saraya district, 13 in Tambacounda, 6 in Saint-Louis, including 5 of the 21 posts in Richard Toll district, and 1 in Kaolack.

**Fig 5.**
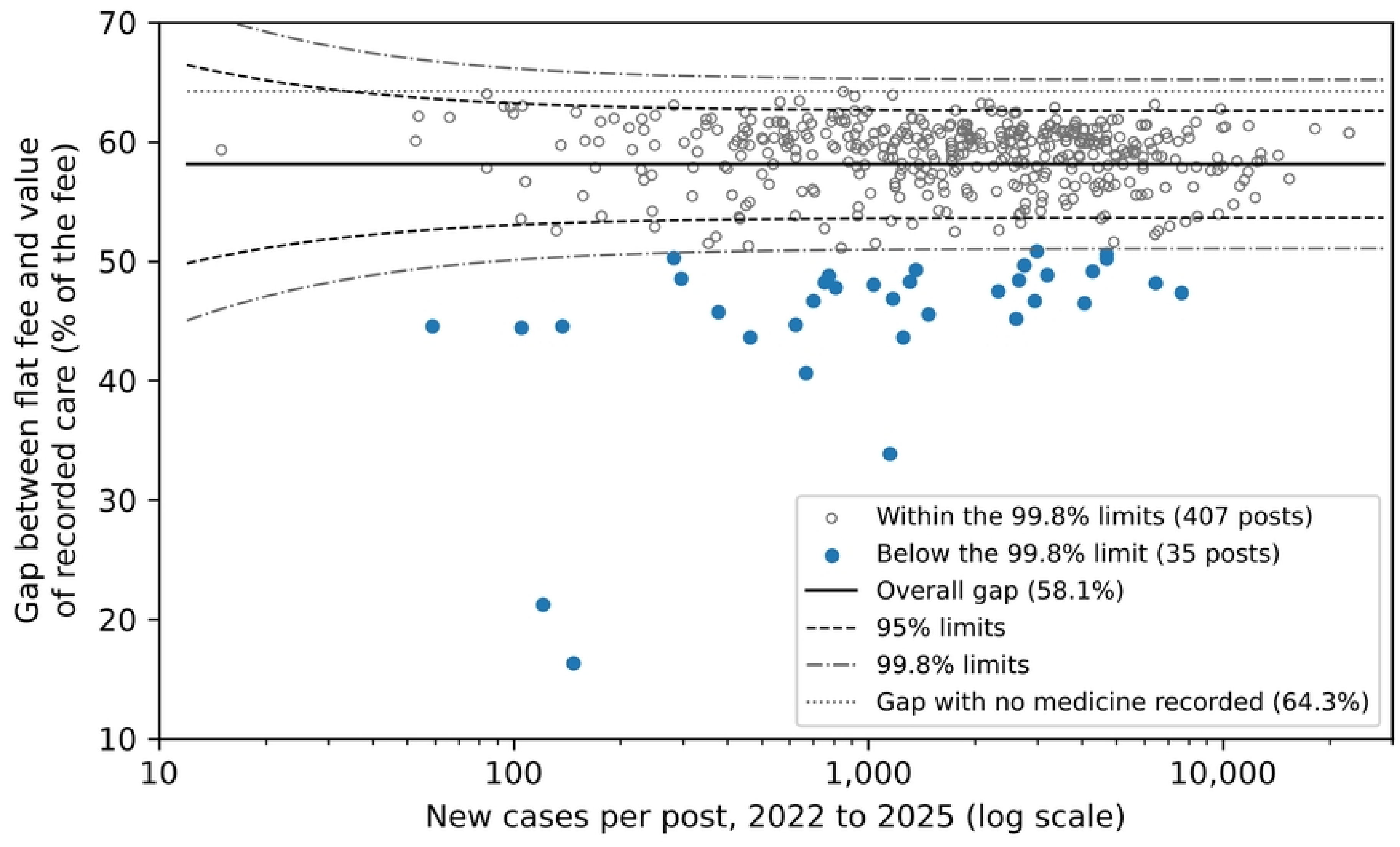
Gap between flat-fee payments and the value of recorded care at 442 health posts, 2022 to 2025, against new cases, with limits adjusted for overdispersion.

Of the 35 posts below the 99.8% limit, 21 drew at least a fifth of their new cases from malaria, all in Kédougou and Tambacounda, and 12 classified at least a tenth as pneumonia. Their median malaria share was 28.4% of new cases, against 0.3% at other posts. Because paracetamol for confirmed malaria and amoxicillin for pneumonia add to the value of recorded care, these posts came closer to the fee. They also classified a median 23.5% of respiratory infections as pneumonia, against 3.1% at other posts, although respiratory infections made up a similar share of their new cases (25.3% and 26.4%). Their consultations per new case, treatments per case and recorded stock-outs were similar.

### Sensitivity to reporting completeness

Results changed little among the 247 posts that reported new cases in at least 75% of months and the 173 that did so in at least 90% (Tables 5 and 7). Recorded visits per new episode were 0.98 (95% CI 0.94 to 1.01) and 0.99 (0.96 to 1.02); only pneumonia, among the 247 posts, exceeded one visit (1.08, 95% CI 1.01 to 1.16), consistent with some of the follow-up visits the protocol prescribes. The case-mix cost was below the fee at every post, the fee was 2.4 times the value of recorded care, and 81.7% of posts met the H3 rule, 29% to 33% after offsetting. Imputing unreported months raised 2022 to 2025 totals to 2,377.4 million francs for the fee and 999.0 million for the value of recorded care, almost the same ratio (2.38, against 2.39).

**Table 7.** Main results by reporting completeness, 2022 to 2025.

| **A. Results among posts by share of months with new cases reported** |  |  |  |
| **Measure** | **All posts** | **Posts reporting in at least 75% of months** | **Posts reporting in at least 90% of months** |
|---|---|---|---|
| Posts | 442 | 247 | 173 |
| Median post case-mix cost, francs | 836 | 836 | 835 |
| Posts with case-mix cost below 1,400 francs | 345 of 346 | 241 of 241 | 171 of 171 |
| Flat fee divided by the value of recorded care | 2.39 | 2.39 | 2.39 |
| Gap, % of the fee | 58.1 | 58.2 | 58.1 |
| H3 rule met: posts with potential non-dispensing in at least one month | 279 of 404 (69.1%) | 197 of 241 (81.7%) | 138 of 169 (81.7%) |
| Posts with potential non-dispensing after offsetting | 119 (29.5%) | 80 (33.2%) | 49 (29.0%) |
| **B. Totals under full reporting, 2022 to 2025 (million francs)** |  |  |  |
| **Unreported months** | **Flat fee** | **Value of recorded care** | **Ratio** |
| Counted as no activity (main analysis) | 1,748.5 | 732.5 | 2.39 |
| Replaced by the post's mean of reported months | 2,377.4 | 999.0 | 2.38 |

### Budget impact, 2026 to 2030

Projected for the same protocol care of the four illnesses at the 2025 reporting volume, the flat fee would pay 1,133.4 million francs over 2026 to 2030, fee-for-service 704.8 million (62.2%) and a fee set by illness 703.8 million (62.1%) (Fig 6). With 10% or 20% more volume, fee-for-service would cost 775.3 or 845.7 million (68.4% and 74.6% of the flat fee), more than the fee by illness, and it would cost as much as the flat fee only with 61% more volume. For all episodes, with fee-for-service paying only the value of recorded care, the projection gives 1,208.2 million francs against 2,938.0 million for the flat fee (41.1%); this ratio is a lower bound, because the value of recorded care understates the cost of care.

**Fig 6.**
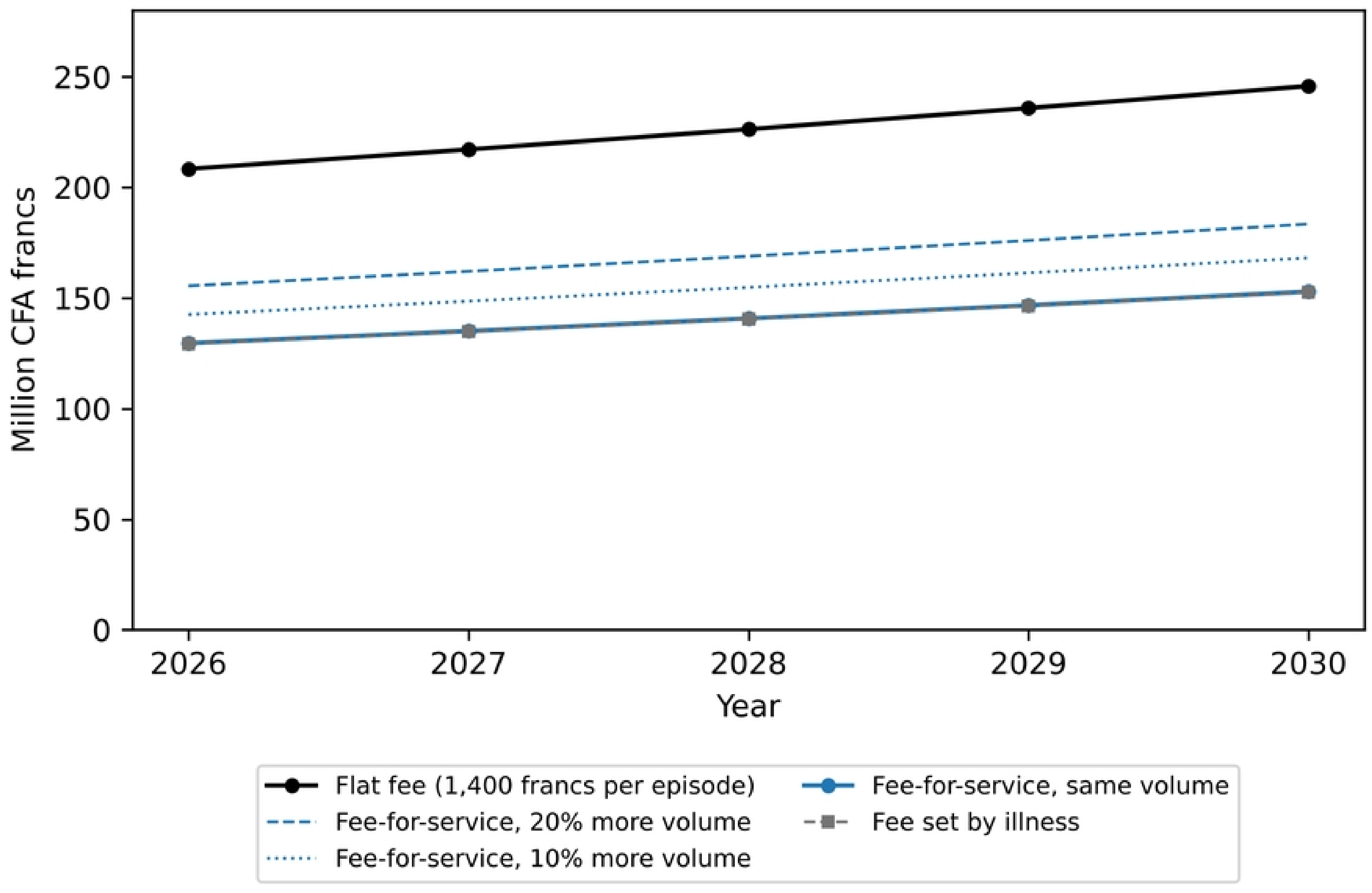
Projected payments for the same protocol care of the four illnesses, 2026 to 2030, at the volume reported in 2025, under the flat fee, fee-for-service with and without 10% or 20% more volume, and a fee set by illness.

## Discussion

### Principal findings

H1 was not supported. The estimated ratio was 0.93 recorded consultations per new case, and 0.98 among posts reporting in at least 75% of months. These estimates should not be read as evidence that an individual illness episode involved fewer than one visit: the numerator and denominator are monthly aggregate indicators that cannot be linked child by child, and incomplete or inconsistent recording can produce a ratio below one. The more defensible inference is that the data do not show recorded consultations substantially exceeding new cases. SEN-CSU claims were unavailable, so duplicate claims or claims that depart from recorded activity could not be assessed. H2 was supported: protocol care cost less than the fee at 345 of 346 posts, and for the four commonest illnesses the fee paid 1.6 times protocol cost. H3 was supported under the main operational definition but was not robust to the sensitivity analysis. Cases without a corresponding treatment record while medicine was reported in stock indicate a potential mismatch in routine data, not proof of deliberate withholding. Compared on the same protocol care, fee-for-service and an illness-specific fee would each cost about two thirds of the flat fee; fee-for-service would also pay for each additional billable visit.

### Recorded care, protocol cost and the cost of care

The fee paid 2.4 times the value of recorded care, an upper bound of its surplus, because DHIS2 records only the consultation and three medicines. The conclusion that the fee exceeds the cost of care does not rest on this ratio; it holds against protocol cost for the four illnesses, and for other conditions it would fail only if their episodes cost more than a consultation with a full course of amoxicillin and a bottle of paracetamol. How far the fee exceeds the cost of other conditions is unknown, and a costing study of these episodes should precede any fee for them.

### Reading the visit count

The protocol asks for a follow-up visit three days after pneumonia treatment starts [28], yet a pneumonia episode generated 1.03 recorded visits, and 1.08 among posts that reported regularly. Either most follow-up visits do not take place, consistent with uneven implementation of IMCI and gaps in the quality of primary care [38,39], or they take place but are not recorded separately. Under fee-for-service, these visits would start to be billed, so visits could rise for legitimate reasons as well as through induced demand; the fee by illness proposed below includes one follow-up visit for pneumonia.

### Differences between posts reflect malaria and diagnosis

Differences between posts were small, although larger than chance, and reflected case mix, as 32 of the 35 posts with smaller gaps than expected either drew a large share of their cases from malaria, whose paracetamol adds to the value of recorded care, or classified many respiratory infections as pneumonia, the illness with the costliest protocol. The first reflects where malaria is concentrated, in Kédougou and Tambacounda, not how posts work, and argues for a fee that varies by illness rather than a single amount. Pneumonia is classified from clinical signs such as fast breathing [28,35], and implementation of the protocol is uneven [38]; in a national facility census in Malawi, the respiratory rate was counted for a full minute in only 17.8% of children with fever and cough or difficult breathing, and 58.8% of children who did not need an antibiotic received one [40]. Four of the 12 pneumonia-classifying posts were in Richard Toll district, which suggests a district practice; these posts warrant medical review of diagnosis rather than a higher fee.

### Medicines in stock but not dispensed: a possible effect of late payment

Potential non-dispensing concerns few cases but many posts, and it is concentrated in a minority of them. One plausible explanation, which our data cannot test because no routine source records when claims are paid, is late payment, since posts pay their suppliers for the medicines they dispense, so delayed reimbursement makes free dispensing costly [13,16–18]. If so, a medicine reported in stock is not always available to a covered child, because the post may keep it for care it will be paid for, or send the family to buy it elsewhere. In Niger, very long reimbursement delays for exempted care drained health centers’ reserves and held up the restocking of drugs [41]. In Senegal, free care programs have faced frequent drug shortages and delayed reimbursement of facilities [42], and in Fatick region, three health posts reported long reimbursement delays, while debts owed to facilities made drug stocks hard to renew [43].

This has two implications. First, potential non-dispensing explains very little of the gap between the fee and the value of recorded care, as the medicines not dispensed were worth 3.1 million francs over four years, 0.3% of the 1,016.1 million gap. The gap lies in the price of the fee. If late payment drives non-dispensing, changing the fee without shortening delays would not change the post’s decision, because delays, not the fee level, drain the post’s cash. Second, protocol adherence is not only a matter of training and supervision, since a post may know the protocol but not apply it to covered children to protect its supply.

Community health insurance schemes, whose contributions the state subsidizes, struggle to attract and keep members. In an analysis of SEN-CSU monitoring data on 618 of the country’s 676 schemes, 26% of eligible people were covered in 2017; state subsidies were often late, and when schemes ran up arrears, providers were paid late and members could be denied care [44]. In Senegal, perceived poor quality of health services is the main reason members drop out of these schemes [45]. A purchaser known as a bad payer thus loses twice, as providers ration care for its beneficiaries, and households have little reason to pay a contribution, even a subsidized one, for an entitlement they cannot use.

### Comparison with other studies

Assessments in nine African countries found that late provider payment pushed providers to levy informal charges [15], reviews of fee removal in Africa describe late reimbursement and stock-outs [13,16,17], and a review of nine middle-income countries found delayed reimbursement in six of them and draws the same lesson as this study, that purchaser capacity and governance should come before any new payment instrument [27]. Ghana’s experience is closest to the reform SEN-CSU envisages. Its national health insurance moved from fee-for-service to diagnosis-related groups to contain rising use and claims and then, as claims expenditure kept rising, piloted capitation for outpatient primary care in 2012 [46]. A review attributes the failure of Ghana’s diagnosis-related fees to the lack of a pilot and prospective evaluation, and in Kenya claims had to be capped and risk investigation units set up [18]. Both experiences argue for testing a new payment mechanism before scaling it up, with the claim verification the current fee lacks.

### Implications for SEN-CSU

The problems SEN-CSU observes come from the level of the fee, from how it is applied, and from medicine availability, not from the choice of the episode as the unit of payment. Most episodes need one visit, so paying per episode exposes posts to little financial risk without rewarding extra visits [5,7]. What makes the fee passive purchasing is the single amount paid whatever illness is treated [2,3], and it is this amount that should change. SEN-CSU could therefore:

1. Keep paying per episode: an episode generated about one recorded visit, and the only excess, for pneumonia among regularly reporting posts, matches the follow-up visit the protocol prescribes, so posts do not multiply visits to be paid more, whereas fee-for-service would cost the same for the same care, reward each extra visit and require every act to be checked.
2. Set the fee by illness at protocol cost and index it: 1,040 francs for malaria, 850 for diarrhea, 770 for cough or cold and 2,060 for pneumonia including a follow-up visit, updated yearly from SEN-PNA prices and reviewed with providers every three years; for other conditions, set the fee from a costing study of their care.
3. Define and enforce the episode: one claim per child and illness within a fixed window, checked against the beneficiary identifier so that a consultation cannot also be claimed as a new case, with medical control targeted at posts that repeatedly leave cases untreated with medicines in stock or whose case mix departs from the norm.
4. Make free care contractually free: write the no-payment rule, the list of medicines, the complaints mechanism and an indicator of family payments into purchasing agreements, with a contracted pharmacy billed directly when a post is out of stock.
5. Measure and shorten payment delays: record when each claim is received and paid, set a contractual payment deadline, publish delays by region, clear any arrears on a known schedule and, if delays exceed the posts’ supplier credit, pay the medicine share of certified claims directly to SEN-PNA or through a revolving advance.
6. If fee-for-service is retained, pilot it first: 12 months in a few districts against comparison districts, at public prices, with a cap per episode, a volume ceiling per post and indicators set in advance.

### Strengths and limitations

The study tested the purchaser’s own hypotheses with routine data on visits, illnesses, treatments and stocks from one information system, for the same posts and months. Protocol cost, computed from reported illnesses, and the value of recorded care, computed from reported treatments, reached the same conclusion independently, across years and regions, and the main results held among posts that reported regularly. Because all results come from DHIS2, SEN-CSU can repeat the tests every year or in other regions without a new survey.

The study also has limitations. First, routine data undercount activity, as posts reported new cases in a median 79.2% of months, unreported months were counted as no activity, and health worker unions have withheld data during strikes [47]. Totals may therefore be underestimated, but the conclusions did not change among posts that reported in at least 75% or 90% of months, and imputing unreported months left the ratio of the fee to the value of recorded care unchanged. Second, H1 compares monthly aggregate consultation and new-case counts; it does not link visits to individual children or episodes. A ratio below one may reflect incomplete or inconsistent recording of either measure and should not be interpreted as a literal count of fewer than one visit per child. SEN-CSU claims were unavailable, so duplicate claims or claims that depart from recorded activity could not be assessed. Third, a follow-up visit recorded as a new case would count as a new episode. Fourth, the value of recorded care covers only the consultation and the medicines DHIS2 records and is a lower bound of the cost of care; we therefore compared payment mechanisms on protocol care, which the protocol defines only for the four illnesses, and the cost of other conditions, 58.8% of new cases, remains unknown. Protocol cost depends on one price list, although every illness but pneumonia stayed below the fee at cession prices and at 1.5525 times public prices (Table 3). Fifth, monthly stock reports, often missing, miss short stock-outs, and no routine source records whether families paid. Sixth, H3 rests on an operational definition: a case left untreated while the medicine was reported in stock is a potential mismatch in the routine records, not evidence of deliberate refusal. It may reflect referral, a medicine the family bought, timing differences between case and treatment reporting, stock-reporting error, or other recording problems. The decision rule is also lenient, since one month of potential non-dispensing counts a post, it was met more often the longer a post was observed, and the sensitivity analysis left a minority of posts. Finally, the study covers health posts in four of the country’s 14 regions, and its results may not apply to health centers or hospitals, which SEN-CSU pays at other rates.

## Conclusions

The flat fee for free child care at Senegal’s health posts is mispriced and weakly enforced, but it is not necessarily the wrong payment instrument. For the four commonest illnesses it paid 1.6 times the cost of protocol care, and protocol care cost less than the fee at nearly every post. The routine data do not show consultations substantially exceeding new cases, although aggregate reporting cannot rule out duplicate or otherwise unsupported claims. Cases without a corresponding treatment record while medicine was reported in stock occurred at many posts, but this finding was not robust to the sensitivity analysis and does not establish deliberate refusal. For the same protocol care, fee-for-service would cost about as much as an illness-specific fee, while creating incentives to increase billable visits. A per-episode fee set by illness at protocol cost, claimed once per episode and checked against treatment records, alongside reliable medicine supply and timely payment, is the more strategic option for SEN-CSU. More broadly, purchasers can use routine data to test assumptions about provider behavior before changing how they pay providers.

## Data Availability

The research database is available on Zenodo (https://doi.org/10.5281/zenodo.24586818). It contains the monthly DHIS2 reports of the 458 public health posts in Kaolack, Kédougou, Saint-Louis and Tambacounda from January 2022 to December 2025, as aggregate counts with no individual-level data.

## Notes

### Competing Interest Statement

The authors have declared no competing interest.

### Author Declarations

This study used secondary, aggregated and anonymised facility-level DHIS2 data, accessed in read-only format. No individual-level data or personal identifiers were collected.

